# Physiological Factors and Agreement Between Plasma Alzheimer Disease Biomarker Assays: A Within-Sample Comparison Across Six Platforms

**DOI:** 10.64898/2026.12.01.26369435

**Authors:** Yi Yang, Ivan Koychev, Ahmet Begde, James B Rowe, Rachel Brohier, Rosanna McEwen-Smith, Vanessa Raymont, the Alzheimer’s Disease Neuroimaging Initiative

**Affiliations:** Department of Psychiatry, University of Oxford, Oxford, UK; Department of Brain Sciences, Imperial College London, London, UK; Department of Clinical Neurosciences, and Cambridge Mind and Brain Institute, and Cambridge University Hospitals NHS Trust, University of Cambridge, Cambridge, UK

**Keywords:** Alzheimer disease, Plasma biomarkers, Phosphorylated tau, Kidney function, Creatine kinase, Assay comparison

## Abstract

**Background:** Applying corrections for kidney function, body size and anaemia across plasma Alzheimer disease biomarker assays assumes each factor is associated with every assay alike. This cohort study tested that assumption within samples.

**Methods:** In 393 Alzheimer’s Disease Neuroimaging Initiative participants, 1,179 samples were assayed on up to six platforms for phosphorylated tau 217 (p-tau217), p-tau181, neurofilament light (NfL) and glial fibrillary acidic protein (GFAP). Each platform pair’s log ratio was regressed on estimated glomerular filtration rate (eGFR), body mass index (BMI), haemoglobin and creatine kinase (CK), with equivalence tested within 5% per standard deviation (SD). Associations with concentrations were also estimated in up to 1,917 participants screened for the Anti-Amyloid Treatment in Asymptomatic Alzheimer’s Disease trial.

**Results:** Per SD higher CK, the C2N to ALZpath p-tau217 ratio differed by −7.18% [95% confidence interval: −10.83, −3.38] and the Roche to Quanterix p-tau181 ratio by −7.41% [−10.11, −4.64]. The CK association with p-tau217 was larger on ALZpath and Janssen, which use an N-terminal detection antibody, than on C2N and Fujirebio, by 5.61% [2.22, 9.04] per SD. Higher CK was associated with higher Roche p-tau181 in both cohorts (9.00% [5.09, 13.06] and 9.35% [7.26, 11.47]). For NfL and GFAP, every factor’s association was equivalent between platforms. For eGFR, BMI and haemoglobin, two, one and three of six p-tau217 pairs were equivalent, with no difference detected otherwise.

**Conclusion:** CK associations with p-tau differed between some assays, whereas NfL and GFAP associations were equivalent. Physiological corrections may need validation on each p-tau217 platform.

## Introduction

Plasma phosphorylated tau 217 (p-tau217) identifies amyloid pathology with high accuracy against positron emission tomography (PET) [1, 2]. A result is classified by comparing a concentration with a fixed threshold, and a blood concentration depends on the volume the protein is diluted in and the rate at which it is cleared. Both vary among the older adults who are tested: kidney filtration affects clearance, body size the dilution volume, and haemoglobin concentration reflects plasma volume. Each is associated with the concentrations of p-tau and of the other blood markers [3–10]. Whether this changes classification is disputed: applying one threshold across body mass index (BMI) groups has been reported to increase misclassification against amyloid PET [5] and subgroup-specific thresholds improve accuracy in chronic kidney disease and anaemia [11], whereas others report p-tau217 concentrations or accuracy to be unaffected by kidney function, in cohorts with few people with chronic kidney disease [12–14]. Two corrections are nevertheless proposed: thresholds specific to kidney function, body size or anaemia [5, 11], and ratios, such as %p-tau217 (p-tau217 as a percentage of non-phosphorylated tau217) and p-tau217 over amyloid-beta 42, which attenuate the association with chronic kidney disease [13, 15]. Applied across assays, both assume that the factor changes the circulating concentration and therefore affects every assay alike.

Physiological factors may also affect assays differently, because they detect different forms of the protein. An effect on the circulating concentration could be corrected alike on every platform; an assay-specific effect could not. For p-tau there is reason to expect an assay-specific effect. In peripheral nerves, half of tau is a larger isoform that is rare in the brain [16]. Both p-tau181 and p-tau217 are present in skeletal muscle [17]. In amyotrophic lateral sclerosis (ALS), plasma p-tau217 was far higher on an assay that also detects peripheral tau than on one restricted to brain tau [18]. Creatine kinase (CK), an index of muscle mass and turnover, is therefore a candidate for an assay-specific effect, alongside kidney function, whose estimated association with p-tau217 has appeared to differ between assays [19, 20]. Such comparisons rest on separately modelled estimates, which cannot distinguish an assay effect from sampling variation, even where several assays measured the same samples [20, 21]. The direct test is whether a factor is associated with the difference between two assays measuring aliquots of the same blood sample, which holds the participant and the sample constant.

Two further assumptions are untested. A ratio removes a shared influence only if both of its components respond to the factor alike, which has not been shown. Moreover, the evidence is almost entirely cross-sectional, the exception being kidney transplantation, after which biomarker concentrations fell towards normal as kidney function improved [22]. Outside kidney failure, whether faster decline in kidney function accompanies faster rise in p-tau217 is unknown.

In the Foundation for the National Institutes of Health biomarker project of the Alzheimer’s Disease Neuroimaging Initiative (ADNI), up to six platforms assayed aliquots of the same blood sample, and the Anti-Amyloid Treatment in Asymptomatic Alzheimer’s Disease (A4) and Longitudinal Evaluation of Amyloid Risk and Neurodegeneration (LEARN) studies provide a large cohort unselected on amyloid status with repeated measurements. A comparison of the accuracy of the ADNI assays against amyloid and tau PET did not account for kidney function [23]. The primary question was whether the associations of estimated glomerular filtration rate (eGFR), BMI, CK and haemoglobin with the plasma concentrations of p-tau217, p-tau181, neurofilament light (NfL), glial fibrillary acidic protein (GFAP) and amyloid-beta differ between assays measuring the same sample. Secondary questions were the size of these associations in each cohort, whether the %p-tau217 ratio cancels them, and whether faster decline in kidney function accompanies faster rise in p-tau217.

## Methods

### Cohorts and samples

Data were obtained from the Alzheimer’s Disease Neuroimaging Initiative (ADNI) database (adni.loni.usc.edu). The ADNI was launched in 2003 as a public-private partnership, led by Principal Investigator Michael W. Weiner, MD. The primary goal of ADNI has been to test whether serial magnetic resonance imaging (MRI), positron emission tomography (PET), other biological markers, and clinical and neuropsychological assessment can be combined to measure the progression of mild cognitive impairment (MCI) and early Alzheimer’s disease (AD). The ADNI cohort comprised 393 participants contributing 1,179 blood samples with at least one non-Quanterix measurement, 1,002 of them assayed on all six platforms [24, 25].

The A4 and LEARN screening cohort comprised 2,330 participants with a screening blood sample, including 1,379 screen failures, and is therefore unselected on amyloid status [26]. The longitudinal cohort comprised 4,408 p-tau217 samples from 1,643 participants, of whom 1,029 had at least two creatinine values spanning at least a year and at least two p-tau217 samples. LEARN participants had a median of one creatinine value and did not contribute to the change analysis.

### Plasma measurements

In ADNI, p-tau217 was assayed by C2N mass spectrometry [27], Fujirebio, ALZpath and Janssen [28–30]; p-tau181, NfL and GFAP by Roche and Quanterix [25]; and amyloid-beta 40 and 42 by C2N, Fujirebio, Roche and Quanterix. In A4 and LEARN the Roche screening panel provided p-tau181, NfL, GFAP and amyloid-beta 40 and 42, and the repeated samples provided p-tau217 from the Lilly immunoassay [31]. Values were converted to pg/mL, except A4 and LEARN p-tau217 (U/mL), and log-transformed, so that coefficients are proportional differences comparable across units. Amyloid-beta 42/40 was the ratio reported by C2N and, for the other platforms, was calculated from amyloid-beta 42 and 40.

### Detection limits

In ADNI, C2N reports 0.65 pg/mL, half its limit of detection of 1.30 pg/mL, for the 424 of 1,179 samples below it. These were left-censored at the limit rather than excluded, since exclusion selects on the outcome. As %p-tau217 is 100 times p-tau217 divided by non-phosphorylated tau217, each ratio was censored at 100 times 1.30 divided by that sample’s denominator. The A4 and LEARN p-tau217 assay reports results outside 0.131 to 1.43 U/mL as below or above the limit of quantification (657 and 20 samples), but the measured concentrations are also provided and were used; the 3 samples without one were excluded.

### Physiological factors

eGFR was computed from serum creatinine by the 2021 Chronic Kidney Disease Epidemiology Collaboration (CKD-EPI) equation [32]. BMI was calculated from measured weight and height in ADNI; in A4 and LEARN, the recorded baseline value was used. The remaining factors came from the routine laboratory panel in both cohorts: CK, aspartate and alanine aminotransferase, urea, haemoglobin, albumin and glucose, with glycated haemoglobin (HbA1c) and C-reactive protein additionally in A4 and LEARN. ADNI measured the panel once, at screening. These values and the creatinine nearest the first blood sample were applied to every sample, and A4 and LEARN used the laboratory visit nearest each sample.

The factors index kidney filtration, body size, muscle mass, plasma volume, liver function, glucose regulation, inflammation and nutrition. CK, the aminotransferases and C-reactive protein were log-transformed. Factors were standardised within cohort and signed so that a positive coefficient denotes the direction in each label. eGFR, BMI, CK and haemoglobin were the primary factors and the remainder exploratory.

### Covariates

Models adjusted for age at sampling, sex, apolipoprotein E (*APOE*) ε4 carriage and amyloid PET in Centiloids [33], from the nearest scan within 180 days of each sample in ADNI and from the screening scan in A4 and LEARN. ADNI models additionally adjusted for time since the first sample and for diagnosis at the first sample. Neither applies to the A4 and LEARN level models: each participant contributed a single screening sample, and all were cognitively unimpaired at entry. Amyloid PET was included because it is a major determinant of the biomarkers, most strongly of p-tau and amyloid-beta 42/40, and may differ across levels of the factors, and diagnosis was included as a partial proxy for disease stage, since prodromal disease is accompanied by lower weight and muscle mass and higher biomarkers.

### Statistical analysis

#### Levels

Each biomarker was regressed on each factor with these covariates, by ordinary least squares or, for C2N p-tau217 and %p-tau217, by the left-censored regression described above, with standard errors clustered by participant because most ADNI participants gave more than one sample [34]. The shape of the eGFR association was examined with a natural cubic spline against a linear term and summarised as the difference from an eGFR of 90. The primary factors were fitted together to examine whether each has an independent association, and, as a sensitivity analysis, estimates were corrected by regression calibration [35] because a single laboratory value attenuates an association. Because eGFR incorporates age and sex, which were also covariates, the analysis was repeated on creatinine. Confounding was examined with E-values [36] for the primary factors and main biomarkers, with amyloid PET as a negative control outcome, and by adding hypertension and diabetes to the level models, the two CK differences and the change models. As diagnosis can be a collider as well as a confounder, ADNI level models were refitted without it, with Centiloid as a spline, at the first sample and in cognitively unimpaired amyloid-negative participants. CK models were repeated by sex, and the primary factors were refitted with laboratory values within one and three years of the sample. Level estimates were adjusted for multiple comparisons by the false discovery rate [37] within each cohort, separately for the primary and exploratory factors.

#### Differences between platforms

Because all platforms assayed aliquots of the same sample, a factor altering the circulating concentration shifts every platform in proportion to its scale, whereas an assay-specific effect creates a between-platform difference beyond it. For each platform pair the log ratio of the two values was therefore regressed on the factor with the same covariates and clustering; a shared effect, including a covariate’s, cancels from this ratio only when the two platforms are proportional on the log scale, so the covariates were retained.

Equivalence was tested by two one-sided tests against a margin of 5% per standard deviation (SD), chosen against published differences in p-tau217 of 15% to 55% between an eGFR of 60 and 45 [20]. A pair not shown to be equivalent was reported as differing when the false discovery rate [37] adjusted q was below 0.05, and otherwise as no difference detected. False discovery rate control was applied within the primary and exploratory sets separately.

As non-proportional assays can differ through scale alone, differences were recomputed after slope correction by Deming regression at three error-variance ratios. A multiple indicators multiple causes (MIMIC) model tested for any assay-specific association per analyte and factor without assuming proportional platforms, omitting C2N for p-tau217 because its values below the detection limit are not quantified. ALZpath and Janssen p-tau217, both run on the Quanterix Simoa platform, use a detection antibody against the N-terminus of tau, whereas Fujirebio uses mid-region antibodies and C2N quantifies a peptide by mass spectrometry [27–30]. Each factor’s association with p-tau217 on the first two assays was also contrasted with that on the other two, as the difference between the mean level coefficients of each pair of assays in the samples measured by all four, with a percentile interval from 1,000 participant-level bootstrap resamples. The contrast was repeated with C2N samples below the detection limit excluded and after slope correction. It was not part of the false discovery rate families and is reported with its interval only. Differences were repeated with C2N samples below the detection limit excluded, with the 47 Fujirebio values at the reporting floor of 0.030 pg/mL left-censored, as a difference of level coefficients, with statin adjustment, with the date of blood collection and in subgroups, and interactions of CK with sex, statin use and renally active medication were tested. With each p-tau217 platform at its Youden-optimal threshold against amyloid PET, with amyloid positivity at a Centiloid of 20 and, as a sensitivity analysis, 24, associations of each primary factor were estimated with discordance between pairs, with its direction, and with each test’s sensitivity and specificity at a fixed amyloid burden.

#### The ratio and its components

On the log scale, a factor’s association with the ratio equals the difference between its associations with the two components. Each factor’s associations with p-tau217, non-phosphorylated tau217 and the ratio were therefore estimated in parallel, with the censoring above: an effect on the whole tau pool cancels in the ratio, whereas an effect on the phosphorylated form does not. Equivalence testing was applied to the ratio, which was re-estimated with samples below the detection limit excluded and with the laboratory’s reported values. The decomposition was repeated for the Lumipulse ratio cleared by the US Food and Drug Administration (FDA), Fujirebio p-tau217 over Fujirebio amyloid-beta 42 [38], and for Fujirebio p-tau217 over Roche amyloid-beta 42 [13], and each sample’s Lumipulse ratio was corrected for its own BMI and compared with amyloid PET.

#### Change over time

First, a hybrid mixed model [39], adjusted for the covariates and trial arm, separated each factor into the participant’s average and the deviation from it at each sample, giving the between-participant and within-participant associations. Second, because change in repeated laboratory values is measured less reliably than their level, the reliability of within-participant change [40] was estimated by a random intercept and slope model, and the within-participant estimate was divided by that reliability where it reached 0.20.

Third, a joint growth model [41] was fitted to both standardised measures, adjusted for age, sex, *APOE* ε4 and Centiloid, with correlated random intercepts and slopes and time centred at the midpoint of follow-up, estimating the correlation between participants’ rates of change from every repeated value. The model was fitted with two optimisation algorithms, overall and in the placebo and solanezumab arms, and refitted with a quadratic time term, under alternative eligibility rules, with a within-visit residual correlation, and with trial arm in the model. Percentile intervals came from 1,000 participant-level bootstrap resamples; non-convergent resamples were counted and excluded.

#### Software and artificial intelligence tools

Analyses were conducted in R 4.5.1 with lme4 [42], nlme, lavaan [43], survival and splines. AI tools assisted with language editing, improving clarity, and verification of reported numerical values against statistical outputs from R. All analyses were conducted and verified by the authors. AI was not used to generate or alter data or results. The authors reviewed the final manuscript and take full responsibility for its content.

## Results

### Participants

Table 1 gives the characteristics of each cohort; the longitudinal cohort was followed for a median of 4.62 years (interquartile range 1.57 to 5.15).

**Table 1.** Characteristics of the participants in each cohort.

| **Characteristic** | **ADNI** | **A4 and LEARN screening** | **A4 and LEARN repeated samples** |
|---|---|---|---|
| Participants | 393 | 2,330 | 1,643 |
| Blood samples | 1,179 | 2,330 | 4,408 |
| Age at the first sample, years | 72.58 (67.62 to 77.90) | 70.54 (67.62 to 74.59) | 70.87 (67.92 to 74.80) |
| Women | 194 (49.36%) | 1,381 (59.27%) | 989 (60.19%) |
| Race, White | 367 (93.38%) | 2,173 (93.26%) | 1,545 (94.04%) |
| Race, Black or African American | 14 (3.56%) | 87 (3.73%) | 37 (2.25%) |
| Race, Asian | 5 (1.27%) | 36 (1.55%) | 33 (2.01%) |
| Race, other or more than one | 7 (1.78%) | 24 (1.03%) | 20 (1.22%) |
| Race, not reported | 0 (0.00%) | 10 (0.43%) | 8 (0.49%) |
| Hispanic or Latino | 21 (5.37%) | 82 (3.55%) | 51 (3.13%) |
| *APOE* ε4 carriers | 132 (33.59%) | 784 (33.98%) | 778 (47.41%) |
| Centiloid | 9.00 (−4.00 to 47.00) | 11.30 (0.32 to 36.93) | 42.42 (13.13 to 73.55) |
| Cognitively unimpaired at the first sample | 209 (53.18%) |  |  |
| Mild cognitive impairment at the first sample | 174 (44.27%) |  |  |
| Dementia at the first sample | 10 (2.54%) |  |  |
| Statin use at the first sample | 198 (50.38%) |  |  |
| eGFR, mL/min/1.73 m<sup>2</sup> | 76.28 (64.28 to 88.40) | 79.98 (69.21 to 91.98) | 80.54 (69.49 to 92.45) |
| eGFR below 60 | 61 (18.37%) | 217 (9.39%) | 133 (8.36%) |
| eGFR below 45 | 9 (2.71%) | 29 (1.25%) | 19 (1.19%) |
| Body mass index, kg/m<sup>2</sup> | 26.94 (24.57 to 29.96) | 27.01 (24.21 to 30.41) | 26.72 (23.94 to 30.09) |
| Creatine kinase, U/L | 103.00 (72.00 to 148.25) | 94.00 (68.00 to 134.00) | 92.00 (67.00 to 133.00) |
| Haemoglobin, g/L | 139.00 (132.00 to 147.00) | 140.00 (132.00 to 147.00) | 136.00 (129.00 to 144.00) |
| Anaemia | 19 (5.72%) | 138 (5.98%) | 174 (10.97%) |
| Follow-up, years | 5.01 (4.02 to 6.54) |  | 4.62 (1.57 to 5.15) |

Continuous measures are the median and interquartile range; counts are the number and the percentage, of all participants for race and of those with a known value otherwise; eGFR and haemoglobin were known for 332 participants in ADNI, 2,312 and 2,308 at screening and 1,590 and 1,586 in the repeated samples. Race and ethnicity were self-reported; other or more than one race combines American Indian or Alaska Native, Native Hawaiian or other Pacific Islander and more than one race. Anaemia is haemoglobin below 130 g/L in men and 120 g/L in women, the WHO cutoffs for adults aged 15 to 65 years, applied here at all ages [44]. Diagnosis and statin use at the first sample are given for ADNI only, because A4 and LEARN enrolled cognitively unimpaired participants and medication data were not available. In the repeated samples, laboratory values are those nearest each participant’s first p-tau217 sample, which for the 933 participants in both the screening and longitudinal cohorts was a median of 56 days after the screening sample. In those participants, median haemoglobin was 139.00 g/L at screening and 137.00 g/L at the first p-tau217 sample, and anaemia 5.36% (50 of 932) and 9.44% (87 of 922); in the 1,125 participants with a second laboratory visit, haemoglobin fell by a median of 4.00 g/L from the first visit to the second, a median of 85 days later, and changed by a median of 0.00 or −1.00 g/L at each of the next six visits. Derivation of each cohort is given in eTable 1 and the datasets for each cohort in eTable 2 (Online Resource 1). ADNI, Alzheimer’s Disease Neuroimaging Initiative; A4, Anti-Amyloid Treatment in Asymptomatic Alzheimer’s Disease; LEARN, Longitudinal Evaluation of Amyloid Risk and Neurodegeneration; *APOE*, apolipoprotein E; eGFR, estimated glomerular filtration rate; p-tau217, phosphorylated tau 217; WHO, World Health Organization.

### Differences between platforms

For each factor, a platform pair was classed as equivalent when the difference between the factor’s associations with the two platforms was shown to lie within 5% per SD, as differing when a difference was detected after false discovery rate adjustment, and otherwise as no difference detected. Equivalence here concerns the association with a factor, not the concentrations the two platforms report. Equivalence was shown for few p-tau217 pairs: of six, two were equivalent for eGFR, one for BMI, three for haemoglobin and none for CK. No difference was detected for the remaining pairs, except C2N against ALZpath for CK, which differed by −7.18% [95% confidence interval (CI): −10.83, −3.38] per SD (Fig. 1). For p-tau181, Roche and Quanterix were equivalent for eGFR, BMI and haemoglobin, and differed for CK, by −7.41% [−10.11, −4.64].

**Fig. 1.**
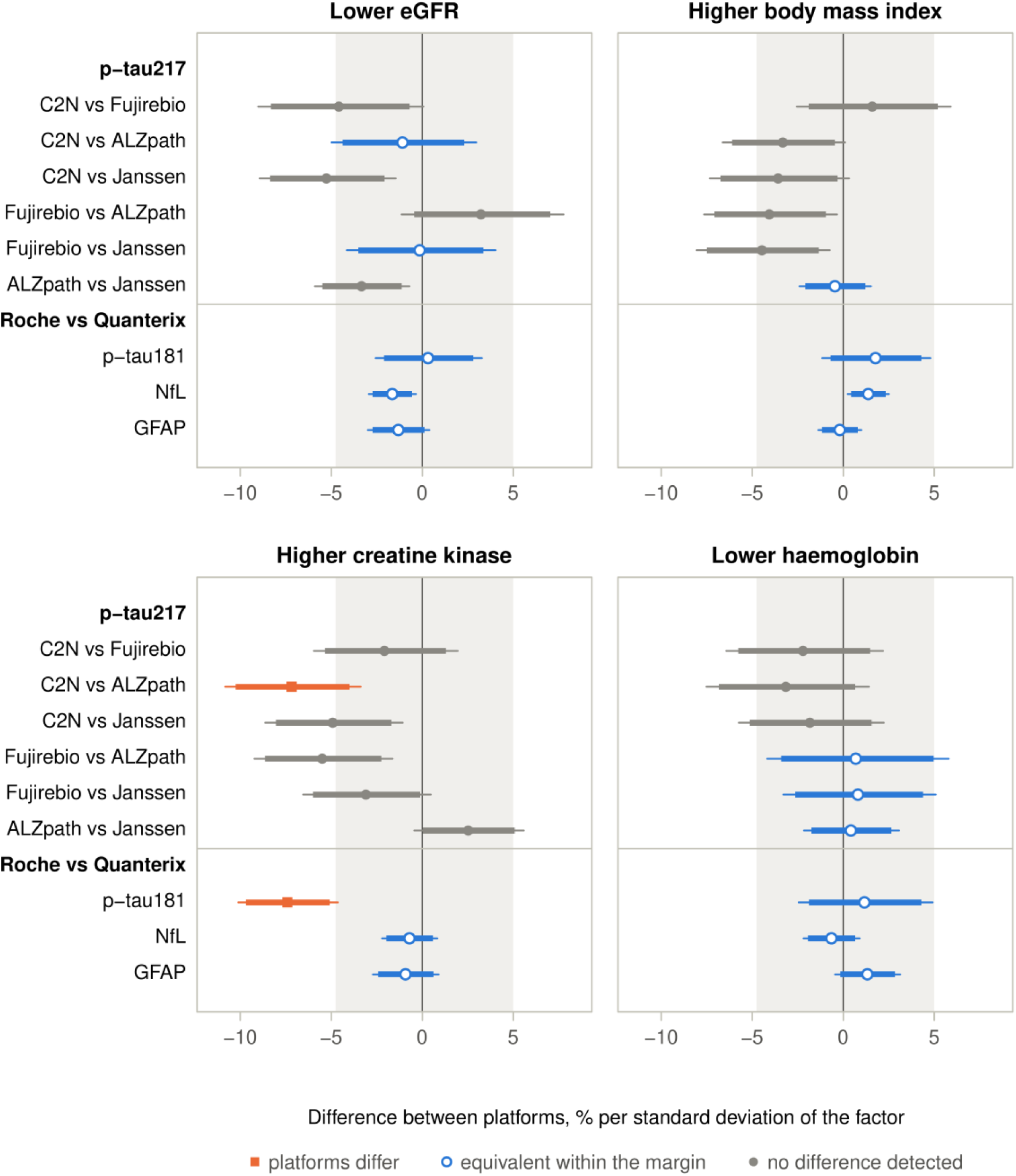
Differences between platforms assaying aliquots of the same sample, by physiological factor. Upper rows: the six pairs of p-tau217 platforms; lower rows: Roche and Quanterix for p-tau181, NfL and GFAP. Each point is the percentage difference in the ratio of the first platform’s concentration to the second’s per standard deviation lower eGFR or haemoglobin, or higher body mass index or creatine kinase; the thick line is the 90% confidence interval and the thin line the 95% confidence interval. The shaded band is the equivalence margin, a ratio of 1.05 per standard deviation in either direction (−4.76% to 5.00%). Orange squares: the platforms differ (false discovery rate adjusted q below 0.05); blue open circles: equivalent (90% interval wholly within the margin); grey filled circles: no difference detected, which includes pairs whose 95% interval excludes zero but whose q is 0.05 or above. Estimates are from 332 to 393 participants for p-tau217 and 301 to 342 for Roche and Quanterix. The 18 amyloid-beta pairs, equivalent for every factor except C2N against Quanterix for amyloid-beta 42 and body mass index, where no difference was detected, are not shown. Counts by analyte and factor are given in eTable 25 and every pair and factor in eTable 26; further analyses are given in eTables 27 to 39 (Online Resource 1). eGFR, estimated glomerular filtration rate; GFAP, glial fibrillary acidic protein; NfL, neurofilament light; p-tau, phosphorylated tau.

For amyloid-beta 40, amyloid-beta 42, amyloid-beta 42/40, NfL and GFAP, every platform pair was equivalent for all four primary factors, except C2N and Quanterix amyloid-beta 42 for BMI, for which no difference was detected. For the five exploratory factors measured in ADNI, no platform pair differed for any analyte: every amyloid-beta, NfL and GFAP pair was equivalent, as were 6 of 30 p-tau217 comparisons and 2 of 5 p-tau181 comparisons, with no difference detected for the remainder.

The MIMIC model, including Fujirebio, ALZpath and Janssen, detected an assay-specific association of CK with p-tau217 (χ² = 14.72, 2 df, q = 0.010). No assay-specific association with p-tau217 was detected for eGFR, BMI or haemoglobin (q = 0.23 to 0.38). Among the other analytes, the only assay-specific association detected was for eGFR with amyloid-beta 40 (χ² = 14.54, 3 df, q = 0.018), although every pairwise difference for that combination lay within the equivalence margin. Among the exploratory factors, an assay-specific association with p-tau217 was detected for aspartate aminotransferase (χ² = 13.20, 2 df, q = 0.027), although no pairwise difference was detected.

At an error-variance ratio of 1.00, the Deming slopes among C2N, ALZpath and Janssen lay between 1.04 and 1.10, and Fujirebio was 1.28 to 1.45 times as steep. The CK differences persisted after slope correction: C2N against ALZpath became −7.64% [−11.57, −3.53], and Roche against Quanterix for p-tau181 −4.75% [−7.20, −2.23]. For eGFR, equivalence of Fujirebio and Janssen was no longer shown (−4.83% [−9.08, −0.38], from −0.14%), whereas C2N and ALZpath were each shown equivalent to Fujirebio.

Excluding the C2N samples below the detection limit left the CK difference between C2N and ALZpath at −7.10% [−10.88, −3.16] and moved the eGFR differences involving C2N towards zero; as a difference of level coefficients, it was −7.49% [−11.50, −3.60]. Adjusting for statin use gave −7.22% [−10.85, −3.44] and −7.45% [−10.13, −4.68] for the two CK differences. Adjusting for the date of blood collection changed no eGFR or CK difference by more than 0.16 percentage points. With the 47 Fujirebio values at 0.030 pg/mL left-censored, the only conclusions to change were two of the three haemoglobin equivalences, both involving Fujirebio, which were no longer shown.

Among the p-tau217 assays, the CK association was larger on ALZpath and Janssen, which use an N-terminal detection antibody, than on C2N and Fujirebio (Fig. 2), by 5.61% [2.22, 9.04] per SD. This was 5.39% [2.06, 8.83] with C2N samples below the detection limit excluded and 5.87% [2.79, 9.04] after slope correction at an error-variance ratio of 1.00. For BMI, the association was weaker on ALZpath and Janssen than on C2N and Fujirebio, by 4.22% [1.25, 7.52], and by 2.65% [−0.12, 5.50] after slope correction, so a difference for BMI was not established. No difference was detectable for eGFR (1.16% [−1.92, 4.60]) or haemoglobin (0.83% [−2.87, 5.22]).

**Fig. 2.**
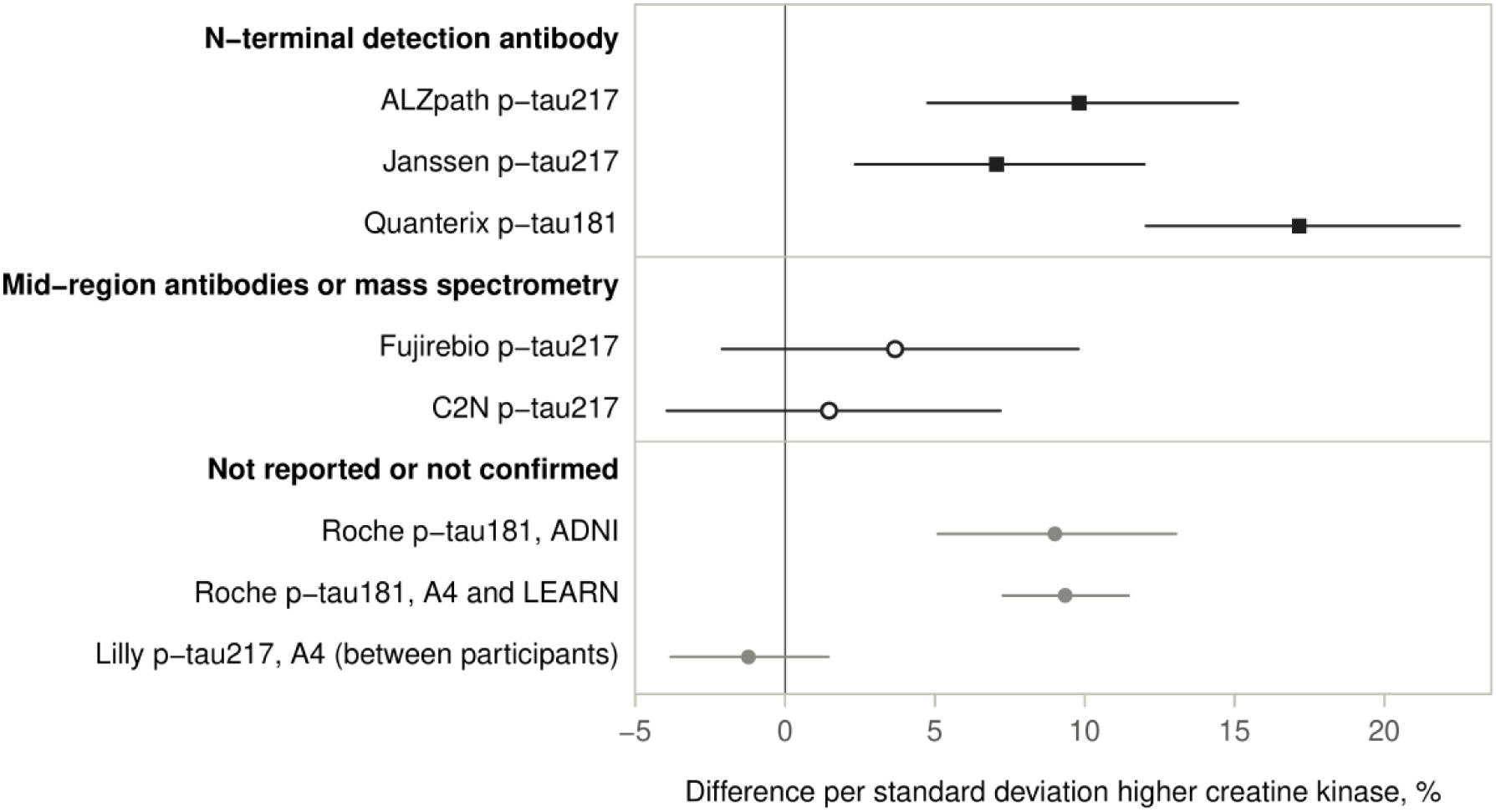
Creatine kinase and plasma p-tau by assay, grouped by detection antibody. Each point is the percentage difference in concentration per standard deviation higher creatine kinase, with its 95% confidence interval, as given in Table 2; estimates are from ADNI unless stated. The Lilly estimate is the between-participant association in A4 given in Table 4. Filled squares: assays with an N-terminal detection antibody; open circles: Fujirebio, which uses mid-region antibodies, and C2N, which uses mass spectrometry; grey circles: assays that were not classified, because the detection antibody of Roche p-tau181 has not been reported and that of the Lilly assay in A4 could not be confirmed. The contrast between the two groups of assays is given in eTable 40 (Online Resource 1). ADNI, Alzheimer’s Disease Neuroimaging Initiative; A4, Anti-Amyloid Treatment in Asymptomatic Alzheimer’s Disease; LEARN, Longitudinal Evaluation of Amyloid Risk and Neurodegeneration; p-tau, phosphorylated tau.

**Table 2.**
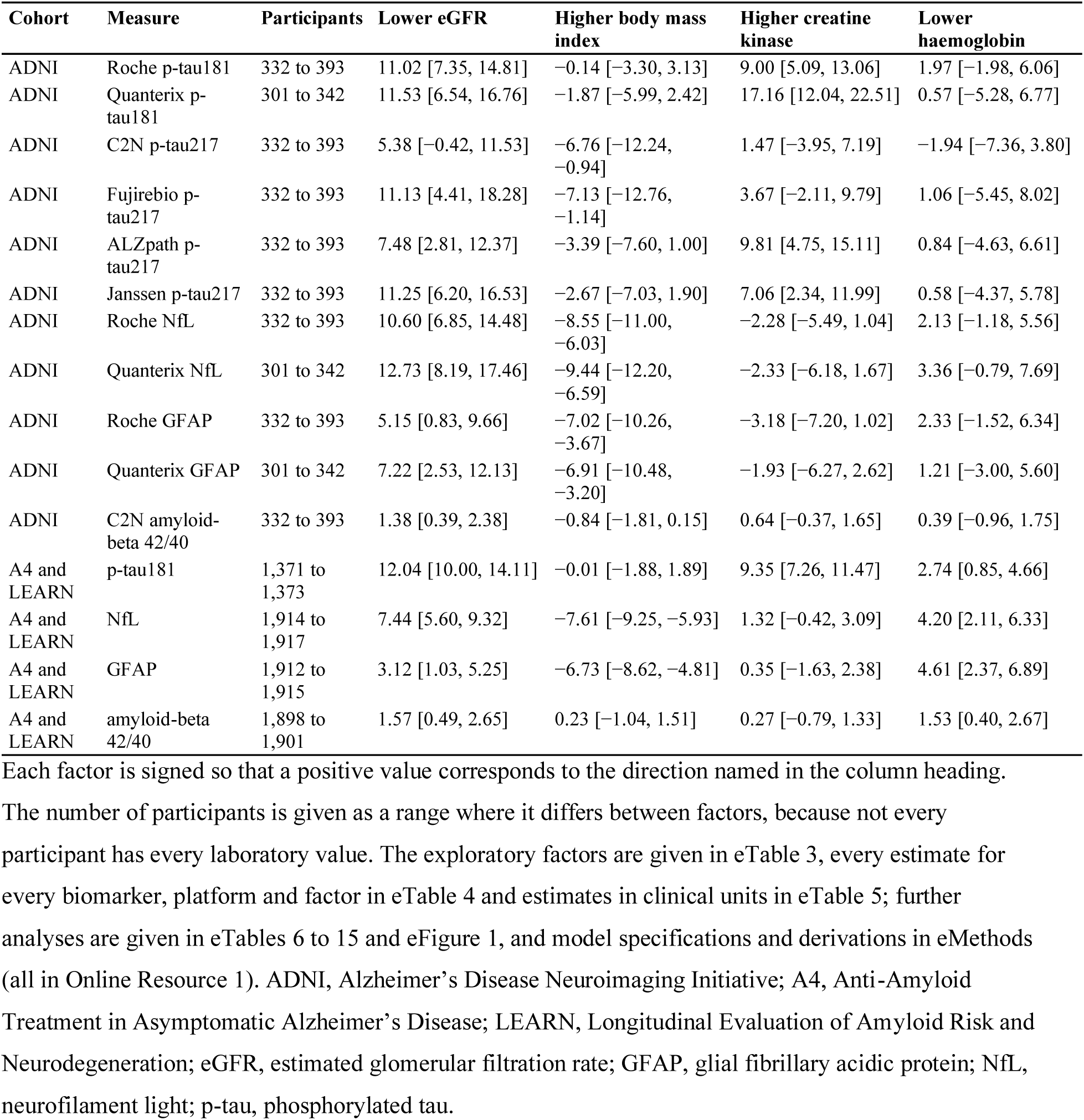
Physiological factors and plasma biomarker concentrations in ADNI and in A4 and LEARN, as the percentage difference per standard deviation of the factor with a 95% confidence interval.

| **Cohort** | **Measure** | **Participants** | **Lower eGFR** | **Higher body mass index** | **Higher creatine kinase** | **Lower haemoglobin** |
|---|---|---|---|---|---|---|
| ADNI | Roche p-tau181 | 332 to 393 | 11.02 [7.35, 14.81] | −0.14 [−3.30, 3.13] | 9.00 [5.09, 13.06] | 1.97 [−1.98, 6.06] |
| ADNI | Quanterix p-tau181 | 301 to 342 | 11.53 [6.54, 16.76] | −1.87 [−5.99, 2.42] | 17.16 [12.04, 22.51] | 0.57 [−5.28, 6.77] |
| ADNI | C2N p-tau217 | 332 to 393 | 5.38 [−0.42, 11.53] | −6.76 [−12.24, −0.94] | 1.47 [−3.95, 7.19] | −1.94 [−7.36, 3.80] |
| ADNI | Fujirebio p-tau217 | 332 to 393 | 11.13 [4.41, 18.28] | −7.13 [−12.76, −1.14] | 3.67 [−2.11, 9.79] | 1.06 [−5.45, 8.02] |
| ADNI | ALZpath p-tau217 | 332 to 393 | 7.48 [2.81, 12.37] | −3.39 [−7.60, 1.00] | 9.81 [4.75, 15.11] | 0.84 [−4.63, 6.61] |
| ADNI | Janssen p-tau217 | 332 to 393 | 11.25 [6.20, 16.53] | −2.67 [−7.03, 1.90] | 7.06 [2.34, 11.99] | 0.58 [−4.37, 5.78] |
| ADNI | Roche NfL | 332 to 393 | 10.60 [6.85, 14.48] | −8.55 [−11.00, −6.03] | −2.28 [−5.49, 1.04] | 2.13 [−1.18, 5.56] |
| ADNI | Quanterix NfL | 301 to 342 | 12.73 [8.19, 17.46] | −9.44 [−12.20, −6.59] | −2.33 [−6.18, 1.67] | 3.36 [−0.79, 7.69] |
| ADNI | Roche GFAP | 332 to 393 | 5.15 [0.83, 9.66] | −7.02 [−10.26, −3.67] | −3.18 [−7.20, 1.02] | 2.33 [−1.52, 6.34] |
| ADNI | Quanterix GFAP | 301 to 342 | 7.22 [2.53, 12.13] | −6.91 [−10.48, −3.20] | −1.93 [−6.27, 2.62] | 1.21 [−3.00, 5.60] |
| ADNI | C2N amyloid-beta 42/40 | 332 to 393 | 1.38 [0.39, 2.38] | −0.84 [−1.81, 0.15] | 0.64 [−0.37, 1.65] | 0.39 [−0.96, 1.75] |
| A4 and LEARN | p-tau181 | 1,371 to 1,373 | 12.04 [10.00, 14.11] | −0.01 [−1.88, 1.89] | 9.35 [7.26, 11.47] | 2.74 [0.85, 4.66] |
| A4 and LEARN | NfL | 1,914 to 1,917 | 7.44 [5.60, 9.32] | −7.61 [−9.25, −5.93] | 1.32 [−0.42, 3.09] | 4.20 [2.11, 6.33] |
| A4 and LEARN | GFAP | 1,912 to 1,915 | 3.12 [1.03, 5.25] | −6.73 [−8.62, −4.81] | 0.35 [−1.63, 2.38] | 4.61 [2.37, 6.89] |
| A4 and LEARN | amyloid-beta 42/40 | 1,898 to 1,901 | 1.57 [0.49, 2.65] | 0.23 [−1.04, 1.51] | 0.27 [−0.79, 1.33] | 1.53 [0.40, 2.67] |

Each factor is signed so that a positive value corresponds to the direction named in the column heading. The number of participants is given as a range where it differs between factors, because not every participant has every laboratory value. The exploratory factors are given in eTable 3, every estimate for every biomarker, platform and factor in eTable 4 and estimates in clinical units in eTable 5; further analyses are given in eTables 6 to 15 and eFigure 1, and model specifications and derivations in eMethods (all in Online Resource 1). ADNI, Alzheimer’s Disease Neuroimaging Initiative; A4, Anti-Amyloid Treatment in Asymptomatic Alzheimer’s Disease; LEARN, Longitudinal Evaluation of Amyloid Risk and Neurodegeneration; eGFR, estimated glomerular filtration rate; GFAP, glial fibrillary acidic protein; NfL, neurofilament light; p-tau, phosphorylated tau.

The Roche and Quanterix difference was detected in every subgroup (−6.94% to −8.72%). The C2N and ALZpath difference was −9.94% [−14.71, −4.91] in men and −3.31% [−8.72, 2.41] in women, and −12.77% [−18.82, −6.28] with renally active medication at the first sample and −3.36% [−7.83, 1.33] without. With laboratory values within one year of the sample, the C2N and ALZpath difference was −7.18% [−13.99, 0.17] in 184 participants, and within three years −7.94% [−13.47, −2.05] in 248. No interaction with sex, statin use or renally active medication was detectable for either difference after adjustment for multiple comparisons (q = 0.12 to 0.97); for C2N and ALZpath the tests had 80% power only for interactions of 11.98% to 13.21%.

With each assay at its own threshold and amyloid positivity at a Centiloid of 20, pairs of p-tau217 assays classified 8.53% to 13.13% of samples discordantly, but no primary factor was detectably associated with how often any pair disagreed. CK was associated only with the direction of disagreement between Fujirebio and ALZpath, by −3.53 percentage points [−5.74, −1.32] per SD, towards ALZpath classifying a sample as positive; this held at the other threshold and without C2N samples below the detection limit. At a fixed amyloid burden, higher CK was associated with lower ALZpath specificity, by 6.49 percentage points [2.60, 10.37] per SD, the only one of 40 tests with q below 0.05 (q = 0.043; 0.062 at a Centiloid of 24).

### Physiological factors and biomarker concentrations

Lower eGFR was associated with higher p-tau181, p-tau217, NfL and GFAP on every platform in both cohorts (p-tau217 in ADNI only), the interval including zero only for C2N p-tau217, at 5.38% [−0.42, 11.53] (Table 2). Per SD of lower eGFR, p-tau181 was higher by 11.02% [7.35, 14.81] on Roche in ADNI and by 12.04% [10.00, 14.11] in A4 and LEARN. NfL was higher by 10.60% [6.85, 14.48] and 7.44% [5.60, 9.32], and GFAP by 5.15% [0.83, 9.66] (q = 0.052) and 3.12% [1.03, 5.25]. Amyloid-beta 42/40 was higher by 1.38% [0.39, 2.38] on C2N, by 2.38% [0.77, 4.00] on Roche and by 1.57% [0.49, 2.65] in A4 and LEARN, with no detectable association on Fujirebio or Quanterix. This was less than for its components: amyloid-beta 40 and 42 were each higher on every platform in ADNI (3.83% to 6.53%) and in A4 and LEARN (2.36% [0.55, 4.20] and 5.02% [2.68, 7.42]).

The association was non-linear for p-tau181 in A4 and LEARN (p < 0.001 against a linear term), the difference from an eGFR of 90 reaching 22.38% [16.59, 28.46] at 60 and 68.03% [48.11, 90.63] at 45. For p-tau217 in ADNI, the difference at an eGFR of 45 ranged from 16.02% [−7.24, 45.12] on C2N to 37.17% [13.82, 65.30] on Janssen, and no platform departed detectably from linearity (p = 0.10 to 0.69; Fig. 3), nor did p-tau181, NfL or GFAP in ADNI (p = 0.44 to 0.97) or NfL or GFAP in A4 and LEARN (p = 0.23 and 0.15).

**Fig. 3.**
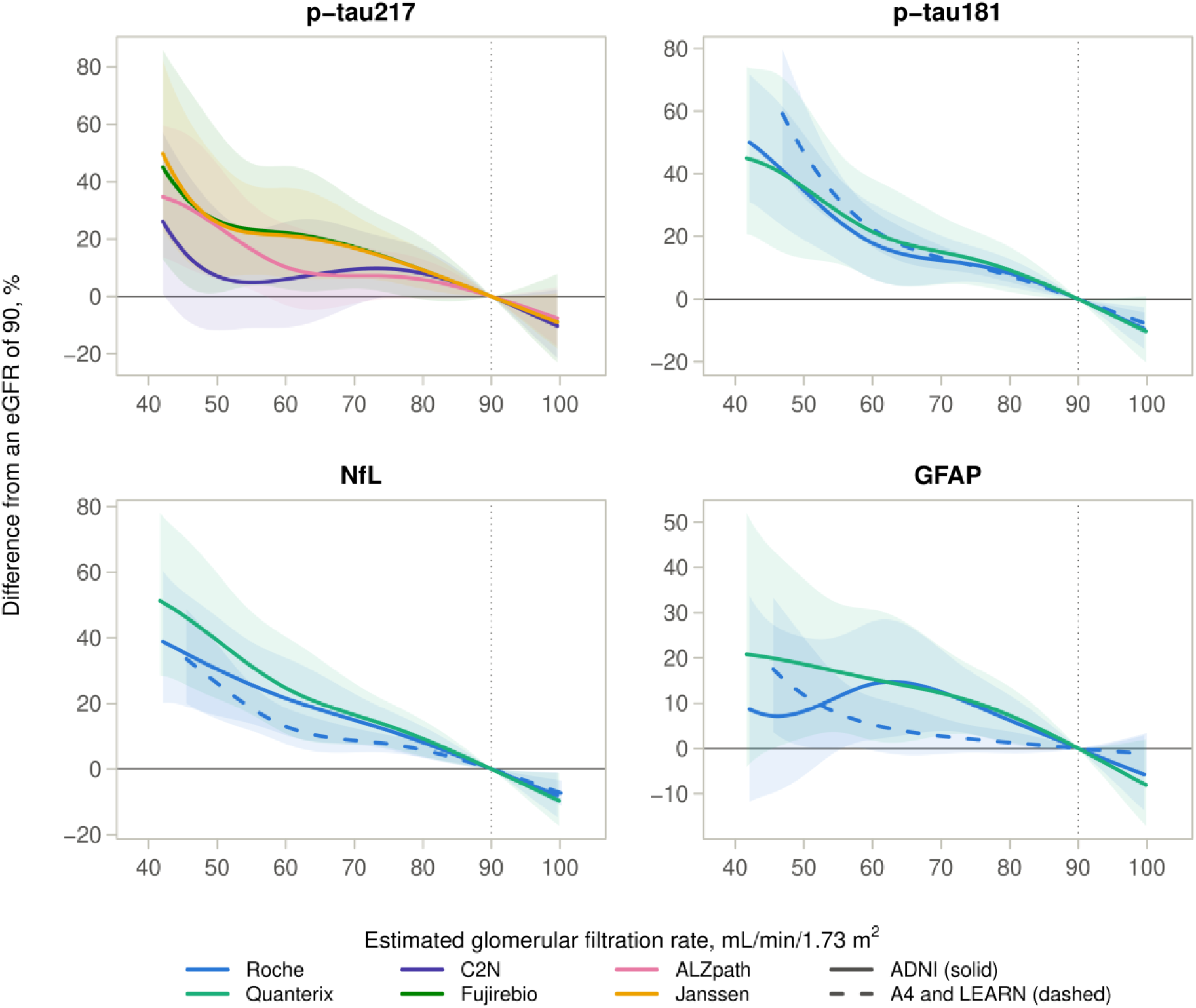
Estimated glomerular filtration rate and plasma biomarker concentrations, modelled as a natural cubic spline with knots at 45, 60 and 75 mL/min/1.73 m². Curves show the percentage difference from an eGFR of 90 for each platform, solid in ADNI and dashed in A4 and LEARN, with 95% confidence intervals, plotted between the 1st and 99th centiles of eGFR. Each curve is estimated separately, so overlapping intervals do not indicate agreement between platforms, which is tested within samples in Fig. 1. For C2N p-tau217 the curve is from a left-censored regression on all samples. Amyloid-beta was not modelled, its linear eGFR associations being 0.65% to 6.53% per standard deviation. Each curve is shown in its own panel in eFigure 2 (Online Resource 1). ADNI, Alzheimer’s Disease Neuroimaging Initiative; A4, Anti-Amyloid Treatment in Asymptomatic Alzheimer’s Disease; LEARN, Longitudinal Evaluation of Amyloid Risk and Neurodegeneration; eGFR, estimated glomerular filtration rate; GFAP, glial fibrillary acidic protein; NfL, neurofilament light; p-tau, phosphorylated tau.

Higher BMI was associated with lower NfL (−8.55% [−11.00, −6.03] on Roche in ADNI; −7.61% [−9.25, −5.93] in A4 and LEARN) and lower GFAP (−7.02% [−10.26, −3.67]; −6.73% [−8.62, −4.81]), but not detectably with p-tau181. For p-tau217, the estimates were −6.76% [−12.24, −0.94] on C2N (q = 0.061) and −7.13% [−12.76, −1.14] on Fujirebio (q = 0.054), with no detectable association on ALZpath or Janssen (Table 2). Higher BMI was associated with higher amyloid-beta 40 on C2N, Fujirebio and Quanterix and with higher amyloid-beta 42 on Fujirebio, Roche and Quanterix (2.11% to 4.90%); on Roche the amyloid-beta 40 estimate was 1.70% [0.16, 3.26] (q = 0.076). Higher BMI was not detectably associated with either in A4 and LEARN, or with amyloid-beta 42/40 in either cohort. Lower haemoglobin was associated with higher p-tau181, NfL, GFAP and amyloid-beta 40, 42 and 42/40 in A4 and LEARN, between 1.53% and 4.61% per SD. In ADNI as a whole, no association of haemoglobin with any biomarker, including p-tau217 on every platform, was established after adjustment for multiple comparisons.

Higher CK was associated with higher p-tau181, by 9.00% [5.09, 13.06] on Roche and 17.16% [12.04, 22.51] on Quanterix in ADNI, and by 9.35% [7.26, 11.47] in A4 and LEARN. Among the p-tau217 assays it was associated with ALZpath, by 9.81% [4.75, 15.11], or 12.54% [6.04, 19.44] per doubling, and Janssen, by 7.06% [2.34, 11.99], but not detectably with C2N, 1.47% [−3.95, 7.19], or Fujirebio, 3.67% [−2.11, 9.79]. CK had no detectable association with NfL, GFAP or amyloid-beta 42/40 in either cohort (−3.18% to 1.32% per SD; Table 2). In A4 and LEARN, higher CK was associated with lower amyloid-beta 40 (−2.63% [−4.36, −0.87]); no association with amyloid-beta 40 or 42 was detectable in ADNI, or with amyloid-beta 42 in A4 and LEARN. With the four primary factors fitted together, eGFR and CK each remained associated with p-tau181, on Roche in ADNI by 10.16% [6.63, 13.80] and 7.81% [4.16, 11.59] and in A4 and LEARN by 10.83% [8.87, 12.83] and 7.79% [5.83, 9.78]. In the same models, fitted for p-tau181 and NfL in both cohorts and GFAP in A4 and LEARN, the BMI and haemoglobin estimates differed from those of the separate models by no more than 2.75 percentage points, and CK was inversely associated with Roche NfL in ADNI (−3.19% [−6.08, −0.22]). In men and women separately, CK was associated with p-tau181 in both sexes in both cohorts (6.59% to 18.79%); with ALZpath p-tau217 it was 12.50% [5.70, 19.73] in men and 7.07% [−0.51, 15.22] in women, and it was not detectable with C2N p-tau217 in either sex.

Among the exploratory factors, the following associations had q below 0.05 after adjustment for multiple comparisons. Higher urea was associated with higher p-tau181 and NfL in both cohorts. Higher aspartate aminotransferase was associated with higher p-tau181 on Quanterix in ADNI and in A4 and LEARN, and with higher NfL in A4 and LEARN. In A4 and LEARN, higher HbA1c was associated with lower NfL and GFAP, and higher glucose with lower p-tau181, NfL and GFAP. Higher urea was also associated with higher amyloid-beta 40 and 42 in A4 and LEARN, with higher amyloid-beta 40 on C2N and Fujirebio and higher amyloid-beta 42 on C2N in ADNI, and with higher non-phosphorylated tau217. In A4 and LEARN, higher aspartate and alanine aminotransferase were associated with lower amyloid-beta 40. No other exploratory association met this criterion, including any with p-tau217 on any platform or with albumin or C-reactive protein.

No primary factor was detectably associated with amyloid PET in either cohort. Models on creatinine instead of eGFR gave every association in the same direction and slightly larger. As a sensitivity analysis, correction for error in a single laboratory value gave larger estimates, for p-tau181 in A4 and LEARN 15.99% with eGFR and 14.39% with CK, against 12.04% and 9.35%. The correction, applied to all the main biomarkers, enlarged every estimate without changing its sign. E-values for the eGFR associations ranged from 1.28 to 1.98, for the CK associations with p-tau181 from 1.67 to 1.94, and for the BMI associations with NfL and GFAP from 1.52 to 1.71. Adding hypertension and diabetes changed no primary estimate by more than 0.71 percentage points, and removing diagnosis, modelling Centiloid as a spline, or both changed the estimates most for C2N p-tau217 with lower eGFR, from 5.38% [−0.42, 11.53] to 8.91% [2.73, 15.46] with both. At each participant’s first sample, no estimate changed by more than 3.23 percentage points. In the 106 to 149 cognitively unimpaired amyloid-negative participants, the estimates for Roche p-tau181 were 12.17% [6.88, 17.72] with lower eGFR and 10.51% [2.45, 19.19] with higher CK, and for Roche NfL −11.15% [−14.37, −7.80] with higher BMI, against 11.02%, 9.00% and −8.55% in the whole cohort. The haemoglobin estimates for p-tau217, p-tau181 and NfL were larger in this subgroup, for example 17.32% [7.29, 28.29] for Fujirebio p-tau217, and the BMI estimate for the Lumipulse ratio was smaller, −4.05% [−11.31, 3.81] against −10.23% in the whole cohort, both estimated by least squares; these intervals are not adjusted for multiple comparisons. In ADNI, laboratory values within one year of the sample gave smaller eGFR associations, for Roche p-tau181 6.66% [1.99, 11.54]. This analysis covered p-tau181 and Roche NfL; within one year the CK associations with p-tau181 were of similar size, 9.32% [4.96, 13.87] on Roche and 17.04% [10.49, 23.98] on Quanterix.

### The %p-tau217 ratio and its components

Per SD of higher BMI, p-tau217 was lower (−6.76% [−12.24, −0.94]) and non-phosphorylated tau217 higher (2.72% [0.16, 5.33]; q = 0.097), so the ratio did not cancel the association (−8.82% [−13.04, −4.40]; −8.53% [−12.63, −4.25], per 5 kg/m²). For eGFR, non-phosphorylated tau217 was higher by 10.33% [7.32, 13.41] and p-tau217 by 5.38% [−0.42, 11.53], leaving the ratio lower, at −4.68% [−8.94, −0.21], but after adjustment for multiple comparisons neither cancellation nor a difference was established, as for CK and haemoglobin, whose components showed no detectable association to cancel. Excluding samples below the detection limit or using the laboratory’s reported values changed no primary conclusion. The Lumipulse ratio magnified the BMI association, to −10.01% [−15.78, −3.84], as did Fujirebio p-tau217 over Roche amyloid-beta 42, and neither demonstrably cancelled the eGFR association (Table 3). In participants with mild cognitive impairment or dementia, the Lumipulse ratio also differed by −11.55% [−19.74, −2.52] (q = 0.032) per SD of lower haemoglobin. Correcting each sample’s Lumipulse ratio for its BMI changed the category of 58 of 1,153 samples, with no detectable net change in agreement with PET at a Centiloid of 20: −0.20 percentage points [−1.92, 1.60] in PET-positive and −0.15 [−2.20, 2.01] in PET-negative samples.

**Table 3.** The %p-tau217 ratio, the FDA-cleared Lumipulse ratio and a ratio used in routine care, with their components, as the percentage difference per standard deviation of the factor with a 95% confidence interval.

| **Factor** | **Numerator** | **Denominator** | **Ratio** | **Conclusion** |
|---|---|---|---|---|
| **%p-tau217 ratio: C2N p-tau217 over non-phosphorylated tau217** |  |  |  |  |
| Lower eGFR | 5.38 [−0.42, 11.53] | 10.33 [7.32, 13.41] | −4.68 [−8.94, −0.21] | inconclusive |
| Higher body mass index | −6.76 [−12.24, −0.94] | 2.72 [0.16, 5.33] | −8.82 [−13.04, −4.40] | does not cancel |
| Higher creatine kinase | 1.47 [−3.95, 7.19] | 2.77 [−0.28, 5.90] | −1.25 [−5.63, 3.34] | inconclusive |
| Lower haemoglobin | −1.94 [−7.36, 3.80] | 0.30 [−2.66, 3.35] | −2.02 [−6.61, 2.81] | inconclusive |
| **Lumipulse ratio (FDA-cleared): Fujirebio p-tau217 over Fujirebio amyloid-beta 42** |  |  |  |  |
| Lower eGFR | 11.38 [4.40, 18.84] | 6.53 [3.84, 9.28] | 4.41 [−2.50, 11.82] | inconclusive |
| Higher body mass index | −6.98 [−12.67, −0.91] | 3.45 [1.35, 5.58] | −10.01 [−15.78, −3.84] | does not cancel |
| Higher creatine kinase | 3.86 [−2.14, 10.22] | 0.76 [−1.54, 3.11] | 3.15 [−3.01, 9.69] | inconclusive |
| Lower haemoglobin | 1.57 [−5.27, 8.91] | 2.24 [−0.98, 5.56] | −0.40 [−8.03, 7.87] | inconclusive |
| **Fujirebio p-tau217 over Roche amyloid-beta 42** |  |  |  |  |
| Lower eGFR | 11.12 [4.14, 18.58] | 6.31 [3.89, 8.78] | 4.49 [−2.38, 11.85] | inconclusive |
| Higher body mass index | −6.77 [−12.49, −0.68] | 2.90 [0.70, 5.15] | −9.37 [−15.13, −3.23] | does not cancel |
| Higher creatine kinase | 3.52 [−2.40, 9.81] | 0.87 [−1.56, 3.36] | 2.68 [−3.46, 9.21] | inconclusive |
| Lower haemoglobin | 1.34 [−5.47, 8.64] | 2.57 [0.16, 5.03] | −1.14 [−8.32, 6.59] | inconclusive |

Estimates for C2N p-tau217 and the %p-tau217 ratio are from left-censored regressions, with the ratio censored at a limit specific to each sample; non-phosphorylated tau217, which has no censoring, is estimated by least squares on all samples. For the two Fujirebio ratios, Fujirebio p-tau217 and the ratio are left-censored at the reporting floor of 0.030 pg/mL, amyloid-beta 42 is estimated by least squares, all three are estimated in the same samples, and false discovery rate adjustment is applied separately for each ratio. The ratio cancels a factor’s association when it is equivalent to zero within the margin of 5% per standard deviation, does not cancel it when it differs from zero after false discovery rate adjustment, and is inconclusive when neither holds. The three ways of handling the C2N detection limit are compared in eTable 16, the Fujirebio ratios for every factor are given in eTable 17, their sensitivity analyses in eTable 18 and the Lumipulse ratio corrected for each sample’s body mass index, against amyloid PET, in eTable 19 (Online Resource 1). eGFR, estimated glomerular filtration rate; FDA, US Food and Drug Administration; PET, positron emission tomography; p-tau217, phosphorylated tau 217.

### Rates of change

In A4, participants with lower average eGFR had higher p-tau217, by 10.56% [7.85, 13.34] per SD between participants, whereas the within-participant association was 1.84% [−0.05, 3.77] (Table 4). The reliability of within-participant change in eGFR was 0.16, so this estimate is attenuated and cannot be read as evidence of no association. For lower haemoglobin the between-participant and within-participant associations were 4.01% [1.09, 7.01] and 0.48% [−1.20, 2.18], and for higher CK −1.22% [−3.82, 1.45] and 0.80% [−0.84, 2.45]. Corrected for the reliability of change of 0.22, the within-participant haemoglobin estimate was 2.17% [−5.25, 10.17]. Haemoglobin was a median of 4.00 g/L lower at the laboratory visit after screening; without the screening visit the between-participant estimate was 4.03% [1.11, 7.04].

**Table 4.** Associations between and within participants, and rates of change, in A4.

| **Factor** | **Participants** | **p-tau217 samples** | **Between participants** | **Within participant** | **Reliability of change** | **Rate correlation** |
|---|---|---|---|---|---|---|
| Lower eGFR | 1,068 | 2,907 | 10.56 [7.85, 13.34] | 1.84 [−0.05, 3.77] | 0.16 | 0.22 [0.06, 0.38] |
| Higher creatine kinase | 1,064 | 2,892 | −1.22 [−3.82, 1.45] | 0.80 [−0.84, 2.45] | 0.07 | 0.05 [−0.14, 0.22] |
| Lower haemoglobin | 1,062 | 2,881 | 4.01 [1.09, 7.01] | 0.48 [−1.20, 2.18] | 0.22 | 0.08 [−0.05, 0.23] |

The between-participant and within-participant associations are percentage differences per standard deviation of the factor with a 95% confidence interval. The rate correlation, from a joint growth model adjusted for age, sex, *APOE* ε4 and Centiloid, is the correlation between the rate of change in the factor and the rate of change in p-tau217, with a bootstrap percentile interval from the resamples that converged (1,000 of 1,000 for eGFR, 892 for creatine kinase and 994 for haemoglobin); eGFR is coded so that a positive correlation means faster decline with faster p-tau217 rise. Body mass index is not shown because it is measured once, at baseline, in A4. Participants and p-tau217 samples are those of the hybrid model; the joint growth model used 1,029 participants with 3,000 p-tau217 samples and 8,698 eGFR and 8,629 creatine kinase values, and 1,028 participants with 2,998 samples and 8,518 haemoglobin values. In Online Resource 1, the hybrid model is given in eTable 20, estimates by trial arm, the difference between the arms and the change in p-tau217 per unit faster eGFR decline in eTable 21, the visit-level analysis of the eGFR correlation in eTable 22, and, for eGFR, the other eligibility rules, the analysis excluding p-tau217 samples outside the quantification range and the quadratic time term in eTable 23. Without the screening laboratory visit, the haemoglobin estimates were 4.03% [1.11, 7.04] between and 0.48% [−1.19, 2.19] within participants, and the rate correlation 0.05 [−0.08, 0.19] (eTable 24). A4, Anti-Amyloid Treatment in Asymptomatic Alzheimer’s Disease; *APOE*, apolipoprotein E; eGFR, estimated glomerular filtration rate; p-tau217, phosphorylated tau 217.

In the joint growth model, the correlation between the rates of eGFR decline and p-tau217 increase was 0.22 [0.06, 0.38]; between participants, p-tau217 rose 0.93% [0.26, 1.67] per year faster for each 1 mL/min/1.73 m² per year faster eGFR decline. The corresponding correlations were 0.05 [−0.14, 0.22] for CK and 0.08 [−0.05, 0.23] for haemoglobin. The eGFR correlation was 0.21 to 0.23 under every sensitivity specification, including one with trial arm in the model; in these participants the mean rate of p-tau217 rise was lower in the solanezumab arm, by 1.94% per year [1.08, 2.79]. The correlation was 0.12 [−0.11, 0.36] in the placebo arm and 0.35 [0.13, 0.59] in the solanezumab arm, and no difference between the arms was detected (difference 0.23 [−0.08, 0.56]).

## Discussion

Applying a physiological adjustment of plasma biomarkers across assays assumes that a factor alters the circulating concentration and so affects every assay alike. Tested on aliquots of the same sample across six platforms, that assumption was not supported for CK and p-tau: CK was associated with p-tau217 on ALZpath and Janssen but not detectably on C2N or Fujirebio, and C2N and ALZpath differed accordingly, as did Roche and Quanterix for p-tau181. For NfL and GFAP, the associations of every primary factor were equivalent between Roche and Quanterix, within 5% per SD. For eGFR, BMI and haemoglobin, equivalence between p-tau217 assays was shown for some pairs and remains unresolved for the rest.

Lower kidney function was associated with higher concentrations of almost every biomarker. The %p-tau217 ratio retained, and the Lumipulse ratio magnified, the association with BMI. In a model of each participant’s underlying rates, kidney function decline correlated 0.22 [0.06, 0.38] with p-tau217 rise. The between-platform comparison is the part of this study least open to confounding. A factor associated with a between-platform difference indicates an assay-specific association, although which factor does so remains open to confounding, as CK may be a proxy for muscle mass or injury. The nearest published work measured ALZpath and C2N p-tau217 in the same 202 participants but did not test whether kidney function was associated with their difference [20]. No primary factor was detectably associated with how often p-tau217 assays disagreed in classification, although CK was associated with the direction of disagreement for Fujirebio and ALZpath and, at one of two amyloid thresholds, with lower ALZpath specificity.

Together, the platform-specific associations, the between-platform differences for p-tau217 and p-tau181 and the MIMIC test, which omitted C2N, indicate that at least part of the CK association with plasma p-tau is assay-specific. Outside p-tau, the only CK associations whose intervals excluded zero in the main and mutually adjusted models were small and inverse (amyloid-beta 40 in A4 and LEARN and, after mutual adjustment, Roche NfL in ADNI), whereas eGFR and BMI were each associated with NfL and GFAP, so the positive CK association appears specific to some p-tau measurements. That does not show that its source is tau: a substance other than tau that some assays detect would give the same pattern.

Assays differ in whether they detect the larger peripheral isoform: in ALS, plasma p-tau217 was 121.3% higher than in controls on ALZpath, whose detection antibody recognises both isoforms, but 20.5% higher on a Lilly assay whose detection antibody binds a region found only in the brain isoforms [18]. Prior evidence on CK and p-tau is mixed: serum CK correlated with plasma p-tau181 in myotonic dystrophy [45] and was positively associated with serum p-tau181 and p-tau217 in spinal muscular atrophy [46], but not in ALS, where p-tau was raised in serum and found in muscle [17]. Among the p-tau217 assays, the CK associations followed the detection antibody. ALZpath and Janssen, which use an N-terminal detection antibody [28–30], were each associated with CK, whereas no association was detectable for Fujirebio, which uses mid-region antibodies [29], or for C2N. The CK association was larger on ALZpath and Janssen than on C2N and Fujirebio, by 5.61% [2.22, 9.04] per SD, and this persisted after slope correction. For p-tau181, the association was larger on Quanterix, which also uses an N-terminal detection antibody [29], than on Roche. The C2N and ALZpath difference was larger in men, who have higher CK than women [47], and in participants taking renally active medication, though neither interaction was established.

This interpretation has limits. The three assays with an N-terminal detection antibody all run on the Quanterix Simoa platform, so antibody and platform cannot be separated; the Quanterix NfL and GFAP assays, on the same platform, had CK associations equivalent to Roche, which argues against an effect of the platform in general but not against one specific to its p-tau assays. The comparison rests on two p-tau217 assays of each kind, and of the four pairs that set one kind against the other, only C2N and ALZpath differed after adjustment for multiple comparisons. The detection antibody of Roche p-tau181 has not been reported, so the pattern could be assessed for p-tau217 only; Roche p-tau181 was itself associated with CK in both cohorts. The insert that distinguishes the larger peripheral isoform lies upstream of the mid-region [16], so that isoform would be expected to be detected by Fujirebio as well and does not by itself explain the pattern. In A4, Lilly p-tau217 showed no detectable between-participant association with CK (−1.22% [−3.82, 1.45]), but the report of that assay [31] does not state whether it uses the detection antibody of the Lilly assay described above [18], so it could not be placed in either group. This design cannot determine whether the part shared by all platforms reflects a true peripheral contribution, which would require assuming that one assay is unbiased.

The ratio result revises rather than contradicts the work that introduced it. The original report found %p-tau217 not significantly correlated with eGFR in cognitively impaired participants, R of −0.11 in one cohort and −0.02 in the other, but still correlated in cognitively unimpaired participants, though less than p-tau217 (R of −0.33 against −0.47) [15]. For BMI the Lumipulse ratio differed more than either component, because the components had opposite associations; for eGFR neither cancellation nor reversal was established. Where the denominator responds more than the numerator, a ratio over-corrects. The Lumipulse ratio reduced the eGFR association from 11.38% to 4.41% but did not demonstrably cancel it, so the view that p-tau217 over amyloid-beta 42 needs no adaptation to kidney function [13] is not yet established. Published data agree in direction [20]: in amyloid-positive participants, C2N %p-tau217 was 5% lower at an eGFR of 45 than at 60 [95% CI: −19, 13]. In participants with mild cognitive impairment or dementia, the group closest to the intended use of the cleared test, the Lumipulse ratio was 11.55% lower per SD of lower haemoglobin; this is a subgroup analysis and needs replication.

As in earlier reports [3–10], kidney function, body size and haemoglobin were each associated with biomarker concentrations: lower eGFR with higher p-tau181, NfL and GFAP on every platform and with higher p-tau217 on three of the four platforms in ADNI and on the Lilly assay in A4, higher BMI with lower NfL and GFAP, and, in the larger cohort, lower haemoglobin with higher p-tau181, NfL and GFAP. For BMI, the p-tau217 estimates were negative on all four platforms but none was established after correction for multiple testing, and the %p-tau217 and Lumipulse ratios were both lower at higher BMI. Misclassification by BMI has been reported for a single threshold [5]; here, correcting each sample’s Lumipulse ratio for its BMI gave no detectable net change in agreement with PET. That analysis was descriptive and its intervals omit the uncertainty in the BMI estimate, so whether the BMI association matters for classification remains unresolved. For p-tau181 in A4 and LEARN the association steepened as eGFR fell, so a linear correction would understate it below 60; this rests on 11 participants with an eGFR below 45, and no p-tau217 platform departed detectably from a straight line.

For within-participant change, the only prior evidence came from kidney failure, where eGFR rose to 49.1 mL/min/1.73 m² 12 weeks after transplantation, from 7.90 in patients not on dialysis, and p-tau181 fell by 71% [22]. The hybrid model’s within-participant estimate is uninformative at a change reliability of 0.16, whereas the joint growth model, using every repeated value, associated faster eGFR decline with faster p-tau217 rise. That correlation compares participants whose kidney function declined at different rates, and does not show that a fall in eGFR within a participant raises p-tau217. It remained between 0.21 and 0.23 with trial arm in the model, with hypertension and diabetes as covariates, and with a residual correlation within visits. The model with trial arm allows for the slower p-tau217 rise in the solanezumab arm. The correlation was 0.12 [−0.11, 0.36] in the placebo arm and 0.35 [0.13, 0.59] in the solanezumab arm. The placebo-arm interval includes zero, so the correlation was not shown in that arm on its own, although no difference between the arms was detected. The two rates could also share a common cause that was not measured.

The level associations compare participants and remain open to confounding; the eGFR E-values of 1.28 to 1.98 are the minimum strength of association that an unmeasured confounder would need with both eGFR and the biomarker, conditional on the measured covariates, to explain them. The between-platform contrast assumes proportional platforms; the CK differences persisted after slope correction, but the eGFR conclusions changed for pairs with Fujirebio. The interaction tests had 80% power only for interactions larger than the CK differences. For p-tau217, 6 of the 24 comparisons (six platform pairs for each of four primary factors) showed equivalence and 1 a difference; for the remaining 17 no difference was detected, so whether those associations are shared between assays remains unresolved. The 5% margin is not small relative to the eGFR associations with p-tau217 estimated here, of 5.38% to 11.25%, or with amyloid-beta 42/40, of 1.38% to 2.38%, and error in a single laboratory value attenuates a difference as it does a level. In ADNI the laboratory panel was measured once, at screening, and applied to samples collected over a median follow-up of 5.01 years; the eGFR associations were smaller with laboratory values within one year of the sample. Serum creatinine is itself a product of muscle, so eGFR and CK are not independent measures, although each retained its association with p-tau181 when the primary factors were fitted together. Cystatin C was unavailable in both cohorts.

The between-platform comparison rests on ADNI alone, because A4 and LEARN measured each biomarker on a single platform, so the platform differences have not been replicated in a second cohort. CK in ADNI had a median of 103.00 U/L (interquartile range 72.00 to 148.25), so the findings should not be extended to neuromuscular disease, in which CK can be far higher. Roche Elecsys p-tau217, now cleared [48], was not studied. White participants made up 93.38% of ADNI and 93.26% of A4 and LEARN screening participants. Analyses were complete-case, with 61 of 393 ADNI participants lacking a laboratory panel.

For an individual result, the concentration was associated with physiology and, for CK and some p-tau assay pairs, so was the agreement between assays. For NfL and GFAP, the associations of every factor examined were equivalent between Roche and Quanterix within 5% per SD, so a linear correction estimated on one platform would differ by less than that on the other. For p-tau217, a CK correction should not be transferred between platforms, and equivalence for eGFR, BMI and haemoglobin was shown for some pairs but not all, so thresholds specific to kidney function, body size or anaemia need validation on each platform; for BMI the %p-tau217 and Lumipulse ratios, used in cleared tests [38, 49], retain the association. Amyloid-beta 42/40 was higher with lower eGFR, a shift towards amyloid-negative results. Whether a fall in eGFR within a participant raises p-tau217 was not established, but as p-tau217 was higher at lower eGFR, on three of four platforms in ADNI and on the Lilly assay in A4, a result may be best interpreted alongside an eGFR measured at the same time.

## Acknowledgements

Data collection and sharing for the Alzheimer’s Disease Neuroimaging Initiative (ADNI) is funded by the National Institute on Aging (National Institutes of Health Grant U19 AG024904). The grantee organization is the Northern California Institute for Research and Education. In the past, ADNI has also received funding from the National Institute of Biomedical Imaging and Bioengineering, the Canadian Institutes of Health Research, and private sector contributions through the Foundation for the National Institutes of Health (FNIH) including generous contributions from the following: AbbVie, Alzheimer’s Association; Alzheimer’s Drug Discovery Foundation; Araclon Biotech; BioClinica, Inc.; Biogen; Bristol-Myers Squibb Company; CereSpir, Inc.; Cogstate; Eisai Inc.; Elan Pharmaceuticals, Inc.; Eli Lilly and Company; EuroImmun; F. Hoffmann-La Roche Ltd and its affiliated company Genentech, Inc.; Fujirebio; GE Healthcare; IXICO Ltd.; Janssen Alzheimer Immunotherapy Research & Development, LLC.; Johnson & Johnson Pharmaceutical Research & Development LLC.; Lumosity; Lundbeck; Merck & Co., Inc.; Meso Scale Diagnostics, LLC.; NeuroRx Research; Neurotrack Technologies; Novartis Pharmaceuticals Corporation; Pfizer Inc.; Piramal Imaging; Servier; Takeda Pharmaceutical Company; and Transition Therapeutics.

Data were also obtained from the Anti-Amyloid Treatment in Asymptomatic Alzheimer’s Disease (A4) study and its companion observational study (LEARN), through the A4 study data repository. The A4 and LEARN investigators contributed data but did not participate in the analysis or writing of this report. The A4 Study is a secondary prevention trial in preclinical Alzheimer’s disease, aiming to slow cognitive decline associated with brain amyloid accumulation in clinically normal older individuals. The A4 Study is funded by a public-private-philanthropic partnership, including funding from the National Institutes of Health-National Institute on Aging, Eli Lilly and Company, Alzheimer’s Association, Accelerating Medicines Partnership, GHR Foundation, an anonymous foundation and additional private donors, with in-kind support from Avid and Cogstate. The companion observational Longitudinal Evaluation of Amyloid Risk and Neurodegeneration (LEARN) Study is funded by the Alzheimer’s Association and GHR Foundation. The A4 and LEARN Studies are led by Dr. Reisa Sperling at Brigham and Women’s Hospital, Harvard Medical School and Dr. Paul Aisen at the Alzheimer’s Therapeutic Research Institute (ATRI), University of Southern California. The A4 and LEARN Studies are coordinated by ATRI at the University of Southern California, and the data are made available through the Laboratory for Neuro Imaging at the University of Southern California. The participants screening for the A4 Study provided permission to share their de-identified data in order to advance the quest to find a successful treatment for Alzheimer’s disease. We would like to acknowledge the dedication of all the participants, the site personnel, and all of the partnership team members who continue to make the A4 and LEARN Studies possible. The complete A4 Study Team list is available on: www.actcinfo.org/a4-study-team-lists.

## Statements and Declarations

### Ethics approval and consent to participate

ADNI, A4 and LEARN were approved by the institutional review board of each participating site, and all participants, and in ADNI their study partners, gave written informed consent; A4 is registered at ClinicalTrials.gov (NCT02008357) and LEARN at ClinicalTrials.gov (NCT02488720). The studies were conducted in accordance with the 1964 Declaration of Helsinki and its later amendments. This analysis used de-identified data under the data use agreement of each study and required no further approval.

### Data availability

ADNI data are available to qualified investigators from the Image and Data Archive of the Laboratory of Neuro Imaging (adni.loni.usc.edu). A4 and LEARN data are available to qualified investigators from the Alzheimer’s Therapeutic Research Institute (a4studydata.org). The authors are not permitted to redistribute either dataset. Analysis code reproducing every table and figure in this report is available at https://github.com/oxford1869/Physiological-Variation-in-Plasma-AD-Biomarkers.

### Author contributions

YY conceived and designed the study, curated and analysed the data, and wrote the first draft. IK and VR supervised the work. JBR, AB, RB and RM-S reviewed and edited the manuscript. All authors read and approved the final manuscript.

## Supplementary Information

Online Resource 1 Supplementary methods (eMethods 1 to 13), supplementary figures (eFigures 1 and 2), supplementary tables (eTables 1 to 40) and supplementary references.

## References

1. Ahn J, Lee EH, Yoo H et al (2025) Tailoring thresholds for interpreting plasma p-tau217 levels. J Neurol Neurosurg Psychiatry 96:722–727. 10.1136/jnnp-2025-335830

2. Kang H, Yoo H, Lee J et al (2025) Plasma phosphorylated tau 217 and amyloid-β 42/40 for amyloid risk in subgroups. Alzheimers Res Ther 17:184. 10.1186/s13195-025-01826-3

3. Syrjanen JA, Campbell MR, Algeciras-Schimnich A et al (2022) Associations of amyloid and neurodegeneration plasma biomarkers with comorbidities. Alzheimers Dement 18:1128–1140. 10.1002/alz.12466

4. Valletta M, Vetrano DL, Rizzuto D et al (2024) Blood biomarkers of Alzheimer’s disease in the community: variation by chronic diseases and inflammatory status. Alzheimers Dement 20:4115–4125. 10.1002/alz.13860

5. Jacobs T, O’Brien C, Figueredo L et al (2025) Body mass index and blood volume influence plasma biomarkers and positron emission tomography classification in preclinical Alzheimer’s disease. Alzheimers Dement 21:e70765. 10.1002/alz.70765

6. Lin Y, Zhao Z, Zhu N et al (2026) Kidney function and blood and cerebrospinal fluid biomarkers in Alzheimer’s disease and related dementias: systematic review and meta-analysis. J Am Soc Nephrol 37:1507–1523. 10.1681/ASN.0000001007

7. Dittrich A, Ashton NJ, Zetterberg H et al (2023) Association of chronic kidney disease with plasma NfL and other biomarkers of neurodegeneration: the H70 Birth Cohort Study in Gothenburg. Neurology 101:e277–e288. 10.1212/WNL.0000000000207419

8. Ramanan VK, Graff-Radford J, Syrjanen J et al (2023) Association of plasma biomarkers of Alzheimer disease with cognition and medical comorbidities in a biracial cohort. Neurology 101:e1402–e1411. 10.1212/WNL.0000000000207675

9. Gasparini F, Valletta M, Vetrano DL et al (2026) Kidney function, Alzheimer disease blood biomarkers, and dementia risk in community-dwelling older adults. Neurology 106:e214446. 10.1212/WNL.0000000000214446

10. Zotcheva E, Strand BH, Sunde A et al (2026) Associations of anthropometry measures across 35 years with late-life plasma p-tau217 and dementia: the HUNT Study. Neurology 106:e218093. 10.1212/WNL.0000000000218093

11. Yun J, Lee J, Shin D et al (2026) Plasma phosphorylated tau 217 cutoffs for amyloid pathology and kidney function, body mass index, and anemia. JAMA Neurol 83:269–279. 10.1001/jamaneurol.2025.5530

12. Nelson HA, La’ulu SL, Erickson JA, Cunningham S, Doyle K (2025) Clinical validation of a plasma p-tau217 immunoassay and evaluation of the impact of kidney function. Alzheimers Dement 21(Suppl 7):e108683. 10.1002/alz70861_108683

13. Mondésert E, Cristol JP, Bargnoux AS et al (2026) Influence of decreased kidney function on plasma biomarkers of neurodegenerative disorders in routine care: confirmation of the interest of ratios. Neurology 106:e214931. 10.1212/WNL.0000000000214931

14. Yang KL, Ma Y, Ennis G et al (2026) Metabolic and renal factors associated with plasma phosphorylated tau analytes used to detect Alzheimer’s disease pathology. Alzheimers Dement (Amst) 18:e70383. 10.1002/dad2.70383

15. Janelidze S, Barthélemy NR, He Y, Bateman RJ, Hansson O (2023) Mitigating the associations of kidney dysfunction with blood biomarkers of Alzheimer disease by using phosphorylated tau to total tau ratios. JAMA Neurol 80:516–522. 10.1001/jamaneurol.2023.0199

16. Koppisetti RK, Barthélemy NR, Horie K et al (2026) Distribution of big tau isoforms in the human central and peripheral nervous system. Ann Neurol 100:709–736. 10.1002/ana.78300

17. Abu-Rumeileh S, Scholle L, Mensch A et al (2025) Phosphorylated tau 181 and 217 are elevated in serum and muscle of patients with amyotrophic lateral sclerosis. Nat Commun 16:2019. 10.1038/s41467-025-57144-7

18. Janelidze S, Ashton NJ, Orduña Dolado A et al (2025) A comparison of p-tau assays for the specificity to detect tau changes in Alzheimer’s disease. Alzheimers Dement 21:e70208. 10.1002/alz.70208

19. Algeciras-Schimnich A (2024) Effect of kidney function on plasma pTau217 concentrations using different pTau217 assays. Alzheimers Dement 20(Suppl 2):e088364. 10.1002/alz.088364

20. Bornhorst JA, Lundgreen CS, Weigand SD et al (2025) Quantitative assessment of the effect of chronic kidney disease on plasma p-tau217 concentrations. Neurology 104:e210287. 10.1212/WNL.0000000000210287

21. Mohammadi S, Rahmani F, Dolatshahi M, Schindler SE, Raji CA (2025) Effects of obesity on plasma biomarker and amyloid PET trajectories in Alzheimer’s disease. Alzheimers Dement (Amst) 17:e70143. 10.1002/dad2.70143

22. Blankenship AE, Yoksh L, Kueck PJ, Mahnken JD, Morris JK, Gupta A (2024) Changes in Alzheimer’s disease blood biomarkers in kidney failure before and after kidney transplant. Alzheimers Dement (Amst) 16:e12614. 10.1002/dad2.12614

23. Chen Y, Wang Z, Chen H, Cui H, Li S; Alzheimer’s Disease Neuroimaging Initiative (2026) Plasma p-tau217 assays effectively predict amyloid status but lack precision for tau staging in Alzheimer’s disease. J Neurol 273:183. 10.1007/s00415-026-13726-z

24. Petersen RC, Aisen PS, Beckett LA, et al (2010) Alzheimer’s Disease Neuroimaging Initiative (ADNI): clinical characterization. Neurology 74:201–209. 10.1212/WNL.0b013e3181cb3e25

25. Schindler SE, Petersen KK, Saef B et al (2024) Head-to-head comparison of leading blood tests for Alzheimer’s disease pathology. Alzheimers Dement 20:8074–8096. 10.1002/alz.14315

26. Sperling RA, Rentz DM, Johnson KA et al (2014) The A4 study: stopping AD before symptoms begin? Sci Transl Med 6:228fs13. 10.1126/scitranslmed.3007941

27. Eastwood SM, Meyer MR, Kirmess KM et al (2024) PrecivityAD2 blood test: analytical validation of an LC-MS/MS assay for quantifying plasma phospho-tau217 and non-phospho-tau217 peptide concentrations that are used with plasma amyloid-β42/40 in a multianalyte assay with algorithmic analysis for detecting brain amyloid pathology. Diagnostics (Basel) 14:1739. 10.3390/diagnostics14161739

28. Ashton NJ, Brum WS, Di Molfetta G, et al (2024) Diagnostic accuracy of a plasma phosphorylated tau 217 immunoassay for Alzheimer disease pathology. JAMA Neurol 81:255–263. 10.1001/jamaneurol.2023.5319

29. Wojdała AL, Vanbrabant J, Bayoumy S et al (2024) Analytical and clinical performance of eight Simoa and Lumipulse assays for automated measurement of plasma p-tau181 and p-tau217. Alzheimers Res Ther 16:266. 10.1186/s13195-024-01630-5

30. Triana-Baltzer G, Moughadam S, Slemmon R et al (2021) Development and validation of a high-sensitivity assay for measuring p217+tau in plasma. Alzheimers Dement (Amst) 13:e12204. 10.1002/dad2.12204

31. Rissman RA, Donohue MC, Langford O et al (2024) Longitudinal phospho-tau217 predicts amyloid positron emission tomography in asymptomatic Alzheimer’s disease. J Prev Alzheimers Dis 11:823–830. 10.14283/jpad.2024.134

32. Inker LA, Eneanya ND, Coresh J et al (2021) New creatinine- and cystatin C-based equations to estimate GFR without race. N Engl J Med 385:1737–1749. 10.1056/NEJMoa2102953

33. Klunk WE, Koeppe RA, Price JC et al (2015) The Centiloid Project: standardizing quantitative amyloid plaque estimation by PET. Alzheimers Dement 11:1–15.e4. 10.1016/j.jalz.2014.07.003

34. Liang KY, Zeger SL (1986) Longitudinal data analysis using generalized linear models. Biometrika 73:13–22. 10.1093/biomet/73.1.13

35. Frost C, Thompson SG (2000) Correcting for regression dilution bias: comparison of methods for a single predictor variable. J R Stat Soc Ser A 163:173–189. 10.1111/1467-985X.00164

36. VanderWeele TJ, Ding P (2017) Sensitivity analysis in observational research: introducing the E-value. Ann Intern Med 167:268–274. 10.7326/M16-2607

37. Benjamini Y, Hochberg Y (1995) Controlling the false discovery rate: a practical and powerful approach to multiple testing. J R Stat Soc Ser B 57:289–300

38. US Food and Drug Administration (2025) 510(k) substantial equivalence determination decision summary K242706: Lumipulse G pTau217/β-Amyloid 1-42 Plasma Ratio. https://www.accessdata.fda.gov/cdrh_docs/reviews/K242706.pdf. Accessed 23 September 2026

39. Neuhaus JM, Kalbfleisch JD (1998) Between- and within-cluster covariate effects in the analysis of clustered data. Biometrics 54:638–645. 10.2307/3109770

40. Rast P, Hofer SM (2014) Longitudinal design considerations to optimize power to detect variances and covariances among rates of change: simulation results based on actual longitudinal studies. Psychol Methods 19:133–154. 10.1037/a0034524

41. MacCallum RC, Kim C, Malarkey WB, Kiecolt-Glaser JK (1997) Studying multivariate change using multilevel models and latent curve models. Multivariate Behav Res 32:215–253. 10.1207/s15327906mbr3203_1

42. Bates D, Mächler M, Bolker B, Walker S (2015) Fitting linear mixed-effects models using lme4. J Stat Softw 67:1–48. 10.18637/jss.v067.i01

43. Rosseel Y (2012) lavaan: an R package for structural equation modeling. J Stat Softw 48:1–36. 10.18637/jss.v048.i02

44. World Health Organization (2024) Guideline on haemoglobin cutoffs to define anaemia in individuals and populations. World Health Organization. https://www.who.int/publications/i/item/9789240088542. Accessed 15 November 2026

45. Takahashi MP, Tatebe H, Takada H et al (2025) Plasma neurofilament light chain and phosphorylated tau are elevated in myotonic dystrophy type 1. J Clin Med 14:8197. 10.3390/jcm14228197

46. Stapf CD, Uzelac Z, Iterbeke L et al (2026) Serum p-tau181 and p-tau217 levels in adolescents and adults with 5q spinal muscular atrophy. J Neurol 273:672. 10.1007/s00415-026-14194-1

47. George MD, McGill NK, Baker JF (2016) Creatine kinase in the U.S. population: impact of demographics, comorbidities, and body composition on the normal range. Medicine (Baltimore) 95:e4344. 10.1097/MD.0000000000004344

48. US Food and Drug Administration (2026) 510(k) substantial equivalence determination decision summary K261686: Elecsys Phospho-Tau (217P) Plasma. https://www.accessdata.fda.gov/cdrh_docs/reviews/K261686.pdf. Accessed 24 November 2026

49. US Food and Drug Administration (2026) 510(k) premarket notification K253240: PrecivityAD2 Test. https://www.accessdata.fda.gov/scripts/cdrh/cfdocs/cfpmn/pmn.cfm?ID=K253240. Accessed 24 November 2026

